# Comparison of the SD Bioline Oncho/LF Ov16/Wb123 IgG4 biplex rapid diagnostic test with Ov16 ELISA for onchocerciasis surveillance in low-prevalence settings

**DOI:** 10.64898/2026.11.29.26369199

**Authors:** Seble Seifu, Bacha Mekonnen, Gezahagn Wondmagegn, Ahlam Awad Mohammed, Kira Barbre, Keri Robinson, Geremew Tasew, Shannon M. Hedtke, Warwick N. Grant, Patrick Lammie, Katherine Gass, Sindew Mekasha Feleke

## Abstract

**Background:** As onchocerciasis programmes transition from control to elimination, reliable diagnostic tools and coordinated assessments are needed in hypoendemic areas. The SD Bioline Oncho/LF IgG4 Biplex rapid diagnostic test (RDT) detects antibodies to *Onchocerca volvulus* (Ov16) and *Wuchereria bancrofti* (Wb123) using whole blood. However, the comparability of results obtained using different sample types and the agreement between the RDT and the SD Ov16 enzyme-linked immunosorbent assay (ELISA) require further evaluation. This study compared RDT results obtained using whole-blood and eluted DBS specimens and assessed agreement between the RDT and ELISA in hypoendemic settings.

**Methodology/Principal Findings:** We conducted a cross-sectional study from October to December 2019 in seven hypoendemic districts in Ethiopia. RDT was performed on heparinised whole-blood specimens in the field and on paired DBS specimens after elution using Ov16 RDT DBS elution buffer. The DBS eluates were also tested using ELISA. Among 9,974 participants, 201 (2.0%) tested positive by whole-blood RDT, 377 (3.8%) by eluted-DBS RDT, and 654 (6.6%) by ELISA. Agreement with ELISA was greater for eluted-DBS RDT than for whole-blood RDT. Of the ELISA-positive participants, 25.2% were positive by whole-blood RDT and 46.0% by eluted-DBS RDT. Overall agreement was 94.74% (κ = 0.366) between ELISA and whole-blood RDT and 95.65% (κ = 0.560) between ELISA and eluted-DBS RDT. Of 9,866 complete results for all tests, 9,248 (93.74%) had concordant results. RDT positivity was consistently higher with eluted DBS than with whole blood across age groups.

**Conclusions/Significance:** ELISA positivity was higher than RDT positivity detected using either whole blood or eluted DBS. Using eluted DBS increased the proportion of both Ov16 & Wb123 RDT-positivity and improved agreement with ELISA compared with whole-blood. These findings indicate that specimen type influences observed seropositivity and should be considered when evaluating antibody-based diagnosis for onchocerciasis elimination mapping. Further studies using independent reference methods are needed to establish diagnostic accuracy in low-transmission settings.

**Author Summary:** Onchocerciasis, or river blindness, is a neglected tropical disease that remains a public health concern in sub-Saharan Africa. As countries move towards eliminating transmission, reliable and accurate integrated cost-effective tests are needed to identify areas where infection levels are low. Rapid diagnostic tests (RDT) can be useful because they are easier to perform in field settings than laboratory-based tests, but their results may vary depending on the type of blood sample used. We compared the SD Bioline Oncho/LF IgG4 biplex RDT using whole blood and DBS elutes with the SD Ov16 ELISA in people living in seven hypoendemic districts of Ethiopia. We found that the ELISA detected antibodies in more people than the RDT. When DBS elutes were used, the RDT detected more positive results and had higher agreement with the ELISA than when whole blood was used. Our findings show that the type of blood specimen can influence the results of antibody-based testing. Using DBS eluates may improve the detection of antibody-positive individuals with the RDT and may be useful in settings where collecting, transporting, and processing whole blood is difficult. Further studies using independent diagnostic methods are needed to determine how accurately these tests identify infection in areas approaching onchocerciasis elimination.

## Introduction

Onchocerciasis, commonly known as river blindness, is a parasitic neglected tropical disease caused by the filarial nematode *Onchocerca volvulus* (Ov) and transmitted by infected *Simulium* blackflies, breeding on fast-flowing water bodies. Adult worms can survive for more than 15 years in humans, producing microfilariae that migrate through the skin and eyes and cause severe itching, skin disease, visual impairment, and irreversible blindness [1, 2]. The disease occurs predominantly in sub-Saharan Africa, with smaller endemic areas in Latin America and Yemen [3]. Although substantial progress has been made in reducing transmission through community directed mass drug administration (MDA) with ivermectin, onchocerciasis remains a public health concern in several African countries, including Ethiopia where over 300 districts are endemic [4–6]. Historically, onchocerciasis control programmes focused primarily on reducing morbidity and preventing blindness in areas with established transmission. Epidemiological mapping relied on clinical and parasitological methods, including nodule palpation and skin-snip microscopy, to identify communities with sufficient evidence of transmission to warrant treatment [7–9]. As programmes have shifted from morbidity control to interruption of transmission and elimination, the diagnostic requirements have also changed. In areas with low transmission, where microfilarial prevalence is low, conventional parasitological methods may have limited sensitivity and may be less suitable for identifying residual transmission [10–13].

Skin-snip microscopy is invasive, and its sensitivity decreases when microfilarial densities are low [10, 14]. Molecular methods such as polymerase chain reaction (PCR) can provide greater analytical sensitivity, but their use requires laboratory infrastructure, equipment, and technical expertise that may not be readily available in field settings [15, 16]. Consequently, antibody-based tests have become increasingly important for epidemiological mapping and surveillance in areas approaching elimination [17, 18].

Antibodies against the *O. volvulus* antigen Ov16 are widely used as a marker of exposure to the parasite [17–19]. The SD Ov16 enzyme-linked immunosorbent assay (ELISA) is a laboratory-based serological assay that detects anti-Ov16 IgG4 antibodies and has been used in epidemiological surveys and elimination-related surveillance [20, 21]. Rapid diagnostic tests detecting anti-Ov16 antibodies provide a potentially more practical approach for field-based testing because they require less laboratory infrastructure and can provide results at the point of testing. The SD Bioline Oncho/LF IgG4 Biplex RDT (hereafter referred to as the biplex RDT) simultaneously detects antibodies against Ov16 and Wb123, providing a potential tool for integrated onchocerciasis and lymphatic filariasis (LF) surveillance, respectively [3, 22–24].

Previous evaluations of Ov16-based RDTs have reported lower rates of positivity than laboratory-based serological assays in some settings, particularly when whole blood is used [22–25]. Dried blood spots (DBS) provide an alternative specimen type that can simplify sample collection, storage, transport, and subsequent laboratory testing. However, differences in antibody detection between whole-blood and DBS testing may influence observed positivity and agreement between diagnostic methods, particularly in low-transmission settings [25].

For hypoendemic areas, evidence comparing the biplex RDT using whole blood and eluted DBS, alongside SD Ov16 ELISA, remains limited. We therefore compared the results of the biplex RDT using whole blood and eluted DBS with those of the SD Ov16 ELISA among participants from seven hypoendemic districts of Ethiopia. We also examined age-specific positivity, pairwise agreement between tests, and concordance across the three testing approaches.

## Methods

### Study design, setting, and period

We conducted a cross-sectional study from October to December 2019 in seven hypoendemic (< 20% nodule prevalence) districts in Ethiopia: North Achefer in the Amhara Region; South Ari and North Ari in Southwest Ethiopia Region; Abeshge and Enemur-Ener in Central Ethiopia Region; and Amaya and Jimma Arjo in the Oromia Region. The study was conducted as part of a larger operational research programme piloting a new onchocerciasis elimination mapping protocol and evaluating diagnostic approaches for onchocerciasis and lymphatic filariasis in areas with low or uncertain transmission.

### Sampling and participant recruitment

The sampling approach included two components. In the first component, three first-line communities were purposively selected in each district based on their proximity to *Simulium* breeding sites, rivers, and/or neighbouring areas with higher historical risk of onchocerciasis.

Approximately 300 participants were recruited from each of these first-line communities. In the second component, 30 communities were selected using systematic random selection from a list, ordered by proximity to rivers and firstline communities, as a proxy for onchocerciasis transmission risk, to increase the probability that communities with all levels of transmission risk were represented in the sample. Approximately 50 participants were systematically selected from households within each of these randomly selected communities. Individuals aged ≥5 years were eligible for recruitment in the purposively selected communities, whereas individuals aged ≥20 years were eligible in random communities. Individuals who were acutely ill, younger than the minimum eligible age, or unable to provide informed consent or assent were excluded. Written informed consent was obtained from adult participants and from parents or guardians of children, with assent obtained from children.

### Sample collection

Approximately 175 µL of capillary blood was collected by finger prick into heparin-coated collection tubes. A portion of the whole-blood specimen was used immediately for the biplex RDT in the field. A volume of 10 µL of blood was applied to each of the six extensions of the TropBio filter paper DBS wheel (Cellabs, Australia; https://www.cellabs.com.au), resulting in a total blood volume of 60 µL per sample. DBS specimens were dried at ambient temperature and subsequently transported to the laboratory, where they were stored at −20°C until testing.

### Antigen testing

#### SD Bioline Oncho/LF IgG4 Biplex RDT using whole blood

The biplex RDT was performed on whole-blood specimens according to the manufacturer’s instruction (https://www.globalpointofcare.abbott/ww/en/product-details/bioline-onchocerciasis-LF-igg4-rapid-test.htm) [24]. Briefly, 10 µL of whole blood was applied to the test device, followed by four drops of assay diluent. The test was interpreted after 20 minutes by trained laboratory personnel according to the manufacturer’s interpretation criteria [24]. The Oncho and LF test lines were recorded separately as positive or negative.

#### SD Bioline Oncho/LF IgG4 Biplex RDT using eluted DBS

For testing using DBS, a single ear containing approximately 10 µL of dried blood was removed from the filter paper one day before testing and placed in a 96-well microtiter plate. The disc was eluted overnight at 2–8°C using the study’s validated elution procedure. For the RDT, 10 µL of elution buffer followed by 10 µL of DBS eluate was applied to the test device, followed by 70 µL of assay diluent. Results were initially assessed after 1 hour and recorded again after 24 hours according to the study protocol. Where the initial and 24-hour interpretations differed, the 24-hour result was used for the final analysis [25].

### SD Ov16 ELISA

Anti-Ov16 IgG4 antibodies were detected using the SD Onchocerciasis IgG4 ELISA according to the manufacturer’s instructions [20]. DBS specimens were transported and tested at the Kenya Medical Research Institute (KEMRI) by trained Ethiopian laboratory personnel. For ELISA testing, DBS specimens were eluted overnight at 4°C in 250 µL of sample dilution buffer. The resulting eluate was used for the assay, with an estimated equivalent of approximately 10 µL of whole blood, corresponding to approximately 5 µL of serum, at an estimated 1:50 serum dilution. A volume of 100 µL of eluate was tested in duplicate together with the appropriate positive and negative controls and calibrators. Horseradish peroxidase-conjugated reagent and tetramethylbenzidine substrate were used according to the manufacturer’s protocol, and absorbance was measured at 450 nm using a bichromatic spectrophotometer (SD Biosensor, Inc., Suwon, Gyeonggi-do, Republic of Korea). The assay cut-off was calculated using the mean calibrator absorbance multiplied by the manufacturer’s calibrator factor. Samples with absorbance values below the calculated cut-off were classified as negative and those at or above the cut-off as positive [20].

### Statistical analysis

Data were analysed using IBM SPSS Statistics version 24 and R statistical software (version 4.5.1) [26]. The primary analysis compared positivity detected by the biplex RDT using whole blood and eluted DBS with positivity detected by the SD Ov16 ELISA. Analyses were restricted to participants with available results for the relevant comparison. For the three-way comparison, only participants with complete results for the whole-blood RDT, eluted-DBS RDT, and SD Ov16 ELISA were included. Pairwise agreement between tests was assessed using overall percentage agreement and Cohen’s kappa (κ), with positive and negative agreement calculated where appropriate. McNemar’s exact test was used to assess differences in paired binary test results. Because no independent reference standard for *O. volvulus* infection was available, the SD Ov16 ELISA was treated as a comparator rather than a definitive reference standard; consequently, RDT positivity among ELISA-positive participants was not interpreted as intrinsic diagnostic sensitivity.

Age-specific seropositivity was assessed using predefined age groups (5-9, 10-14, 15-19, 20-29, 30-49, and >49 years) to explore age-related differences in seropositivity that may reflect variation in cumulative exposure to *O. volvulus* and antibody responses, with potential implications for antibody-based diagnostic test results. These categories were selected for descriptive epidemiological analysis and do not represent a universally standard classification for onchocerciasis serosurveys. For each age group, the proportion testing positive was calculated with exact 95% binomial confidence intervals. The overall association between age group and positivity was assessed using binomial logistic regression with age group included as a categorical predictor. A separate binomial logistic regression model treating the ordered age groups as a continuous score (1–7) was used to assess a linear trend in positivity across age groups. Frequencies and percentages were calculated for each diagnostic method within each age group. Associations between categorical variables were assessed using the chi-square test, where appropriate. All statistical tests were two-sided, and P < 0.05 was considered statistically significant. Data visualisation was performed using the *ggplot2* package [27], and data manipulation was conducted using the *dplyr* package [28] in R [26].

## Results

### Demographic characteristics of the study participants

A total of 10,075 study participants were enrolled in the study. Results were available for 9,974 participants for the primary diagnostic analysis. Complete results for the three diagnostic methods, ELISA, biplex RDT using whole blood, and the same RDT using eluted DBS, were available for 9,866 participants, who were included in the three-way comparison. A separate subset of 2,902 participants had paired whole-blood and DBS results available for the lymphatic filariasis component of the biplex RDT. Among the participants included in the primary analysis, 5,420 (54.3%) were female and 5,495 (55.1%) were aged 20–49 years. The median age was 25 years.

### Diagnostic test comparison Diagnostic positivity

Among the 9,974 participants included in the three-test comparison, 201 (2%) were positive by the SD Bioline Oncho/LF Biplex RDT using whole blood, 377 (3.8%) were positive using eluted DBS, and 654 (6.6%) were positive by the SD Ov16 ELISA. The SD Ov16 ELISA therefore identified a higher proportion of antibody-positive participants than either RDT format, while the eluted-DBS RDT yielded higher positivity than the whole-blood RDT (**Fig. 1**). Among participants from first-line villages, positivity was 1.11% (58/5, 220) by whole-blood RDT, 4.85% (253/5, 220) by eluted-DBS RDT, and 8.70% (454/5, 220) by SD Ov16 ELISA. Among participants from randomly sampled communities, corresponding positivity was 1.28% (58/4, 539), 2.69% (122/4, 539), and 4.19% (190/4, 539), respectively (**Fig. 1**).

**Figure 1.**
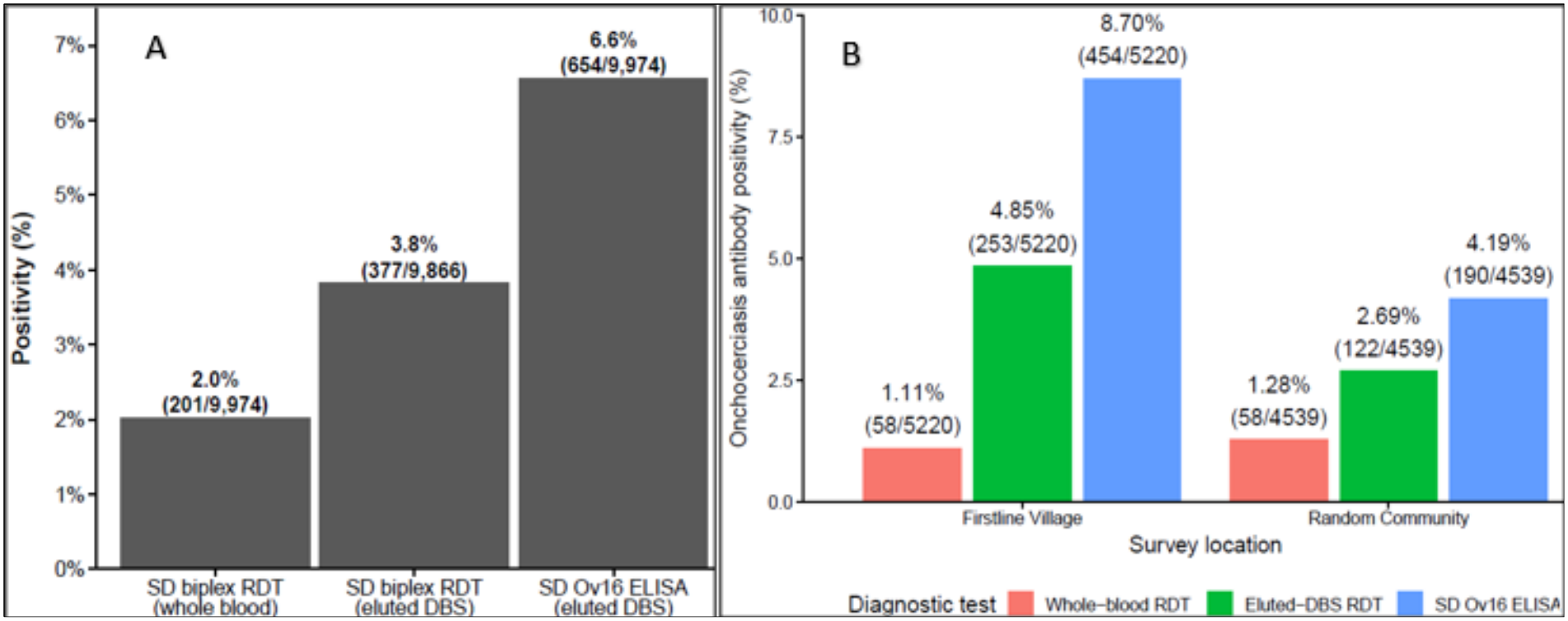
Ov16 antibody positivity by RDTs and ELISA tests (A) and by survey location (B).

### Age-specific positivity

ELISA positivity was higher than that of both biplex RDT formats across all age groups. Among participants with valid results for all three tests (n = 9,760), the numbers tested were in the 5-9 (n = 1,070), 10-14 (1,479), 15-19 (598), 20-29 (2,597), 30-49 (2,739), and > 49 (1,277) years age groups. ELISA positivity was highest among participants aged 10–14 years (152/1,479; 10.3%), followed by those aged 15–19 years (47/598; 7.86%) and >49 years (97/1,277; 7.60%). Eluted-DBS RDT positivity was highest among participants aged 15–19 years (34/598; 5.69%), whereas whole-blood RDT positivity was highest among those aged >49 years (19/1,277; 1.49%). Across all age groups, positivity was higher with the eluted-DBS RDT than with the whole-blood RDT. The association between age group and positivity differed significantly for the eluted-DBS RDT (P = 0.015) and ELISA (P < 0.001), but not for the whole-blood RDT (P = 0.517) (**Fig. 2**).

**Figure 2.**
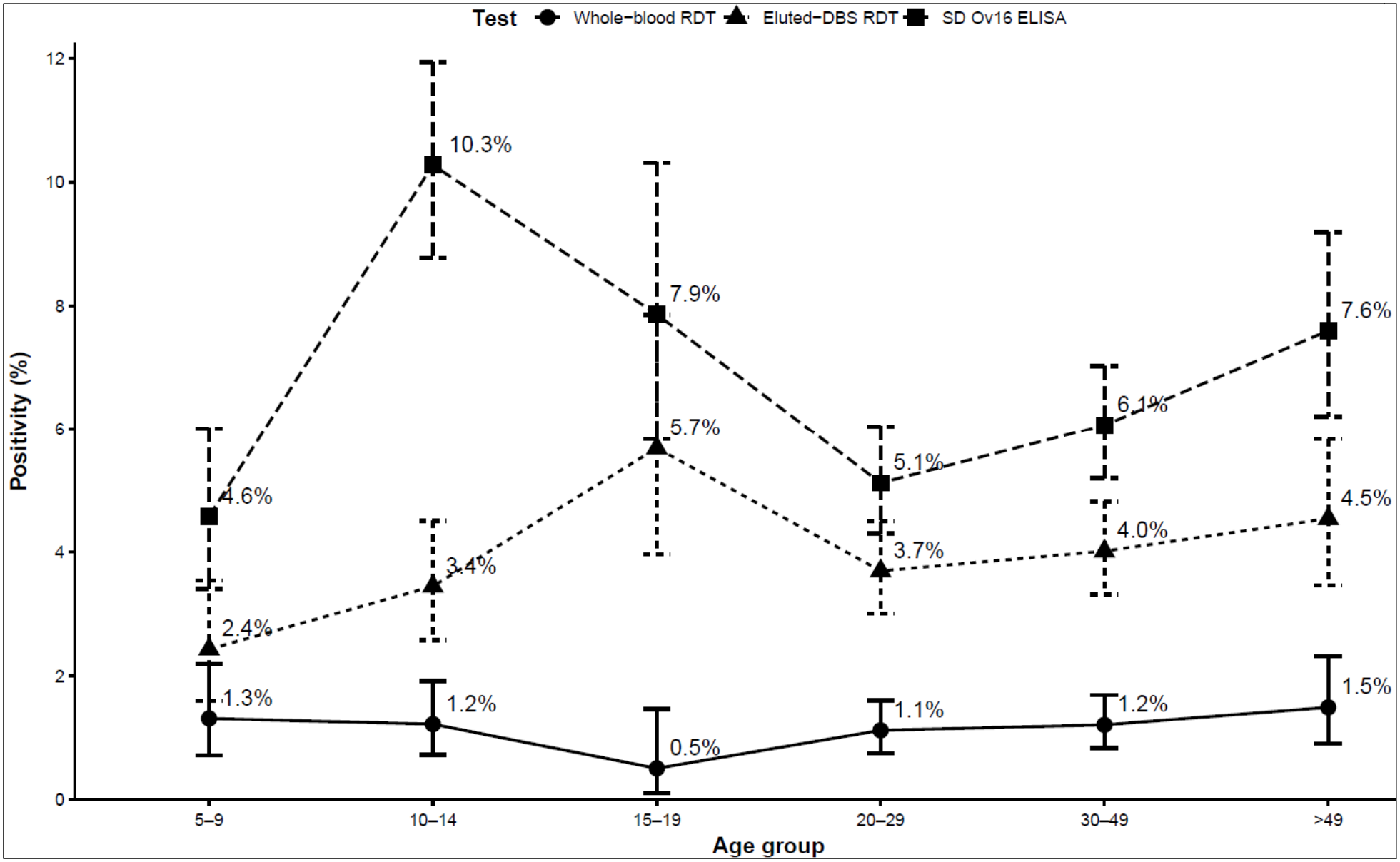
Age-specific positivity of onchocerciasis serological tests

### Agreement between diagnostic tests

Using the ELISA as a comparator, the whole-blood RDT was positive in 25.2% of ELISA-positive participants and negative in 99.6% of ELISA-negative participants. The corresponding proportions for the eluted-DBS RDT were 46.0% and 99.1%, respectively. The overall agreement between the ELISA and whole-blood RDT was 94.74% (κ = 0.366), whereas agreement between the ELISA and eluted-DBS RDT was 95.65% (κ = 0.560). Positive agreement was 38.60% for the ELISA and whole-blood RDT and 58.15% for the ELISA and eluted-DBS RDT, while negative agreement was 97.25% and 97.71%, respectively. Agreement between the whole-blood and eluted-DBS RDTs was 97.04% (κ = 0.476), with positive and negative agreement of 48.95% and 98.48%, respectively (**Fig. 3**). McNemar’s exact test indicated significant differences in the paired positivity results for all three pairwise comparisons (all exact P < 0.001).

**Figure 3.**
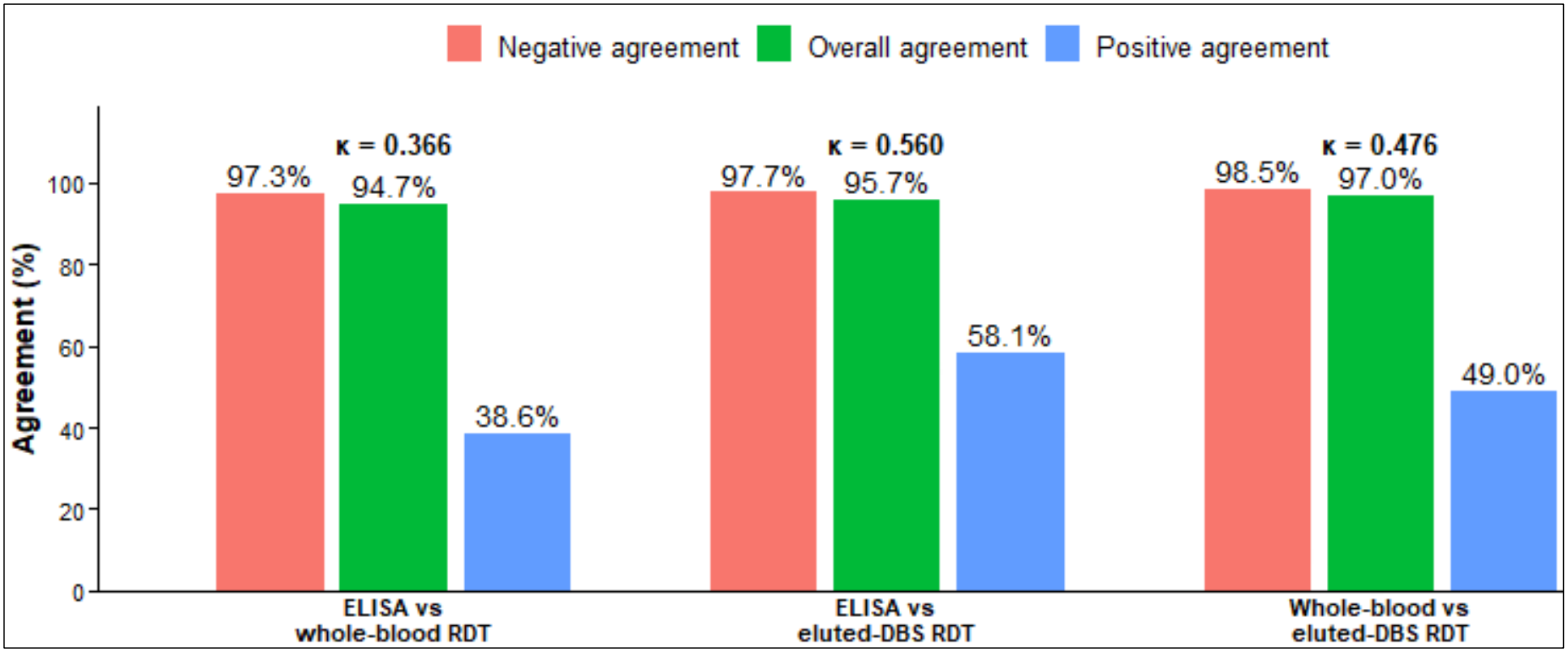
Pairwise agreement and Cohen’s kappa between Ov16 ELISA and rapid tests (RDTs)

### Three-way concordance of tests result

Among the 9,866 participants with complete results for all three diagnostic approaches, 9,248 (93.74%) had concordant results, comprised of 132 (1.34%) participants who were positive by all three tests and 9,116 (92.40%) who were negative by all three tests. The remaining 618 (6.26%) participants had discordant results (**Fig. 4**). The most frequent discordant pattern was ELISA-positive, whole-blood RDT-negative, and eluted-DBS RDT-negative, observed in 318 participants (3.22%).

**Figure 4.**
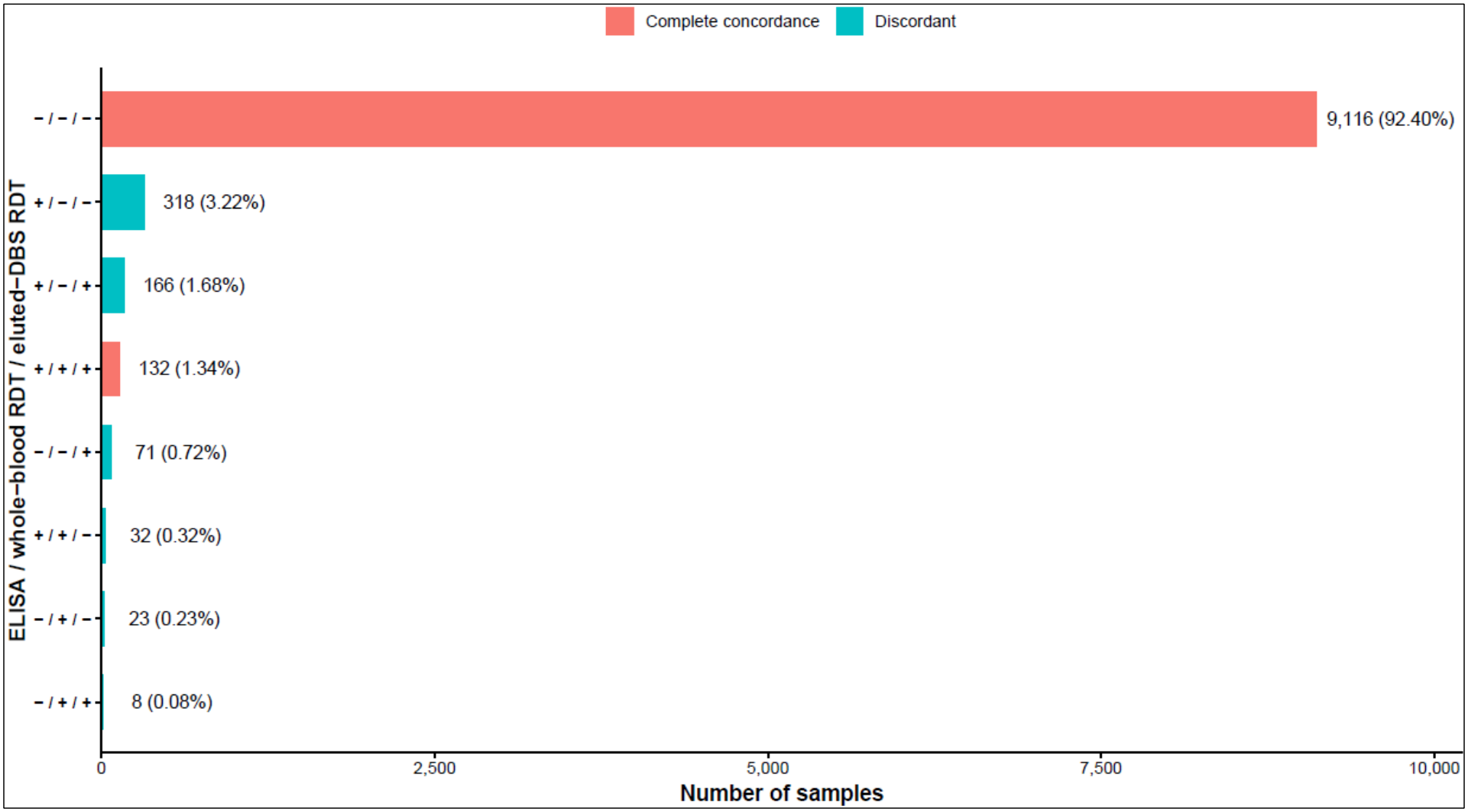
SD Ov16 ELISA, SD Bioline RDTs with whole blood and eluted DBS tests concordance results plot.

### Lymphatic filariasis and dual positivity

Among the 2,902 participants with paired whole-blood and eluted-DBS RDT results, LF antibody positivity was higher when the RDT was performed using eluted DBS than whole blood, with 95 (3.3%) participants testing positive using eluted DBS compared with 35 (1.2%) using whole blood. Similarly, onchocerciasis positivity was higher with eluted DBS (204/2, 902; 7.0%) than with whole blood (110/2, 902; 3.8%). Dual positivity for both onchocerciasis and LF was also higher using eluted DBS (30/2, 902; 1.0%) than whole blood (7/2, 902; 0.2%) (**Fig. 5**).

**Figure 5.**
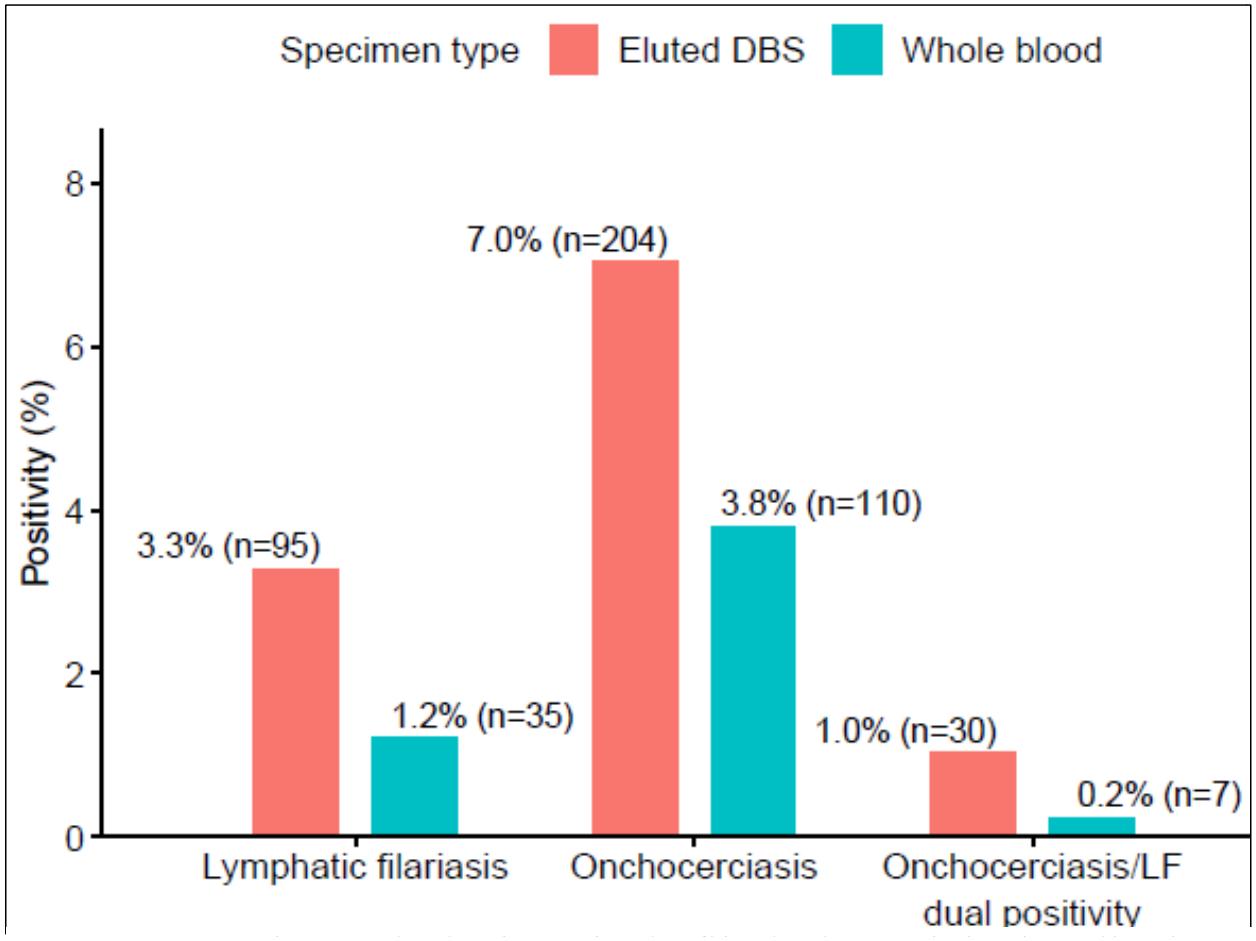
Onchocerciasis, lymphatic filariasis, and dual antibody positivity detected by the SD Bioline Oncho/LF Biplex RDT using whole blood and eluted DBS.

## Discussion

In this study of prevalence of antibodies against onchocerciasis among participants in seven hypoendemic districts of Ethiopia, observed antibody positivity varied according to both the diagnostic method and specimen type. ELISA positivity was higher than positivity detected by the biplex RDT using either whole blood or eluted DBS, while the RDT produced more positive results when performed using eluted DBS than when performed using whole blood.

The higher positivity observed with the ELISA is consistent with previous evaluations showing differences in positivity between laboratory-based Ov16 assays and RDTs [3, 20, 21]. Differences in assay design may contribute to the variation in positivity observed between the ELISA and the biplex RDT, even when the same specimen type is used. Differences in antigen presentation, antibody-binding and detection reagents, signal amplification, analytical detection thresholds, and result interpretation may influence the detection of low concentrations of Ov16-specific IgG4 antibodies [19, 29]. For DBS specimens, differences in elution efficiency and specimen matrix effects may also affect antibody availability for detection [25]. These factors may contribute to discordant results, particularly in low-prevalence populations, where antibody concentrations may be close to the detection threshold of one or both assays. However, the relative contributions of these mechanisms were not directly evaluated in this study.

These differences in positivity between the ELISA and RDT also have important implications for onchocerciasis surveillance in low-prevalence settings. ELISA may be advantageous for laboratory-based screening of large numbers of specimens, whereas the RDT offers rapid results, simpler procedures, and the potential for decentralised testing in settings with limited laboratory infrastructure. In settings approaching elimination, missed seropositive individuals may lead to underestimation of exposure and potentially reduce the ability to identify areas requiring further investigation. However, Ov16 seropositivity indicates an antibody response associated with exposure rather than necessarily current infection, and antibodies may persist after exposure. Conversely, these data indicate that programs should exercise caution when interpreting the results from a negative assay, as the discordance observed in this study implies that specificity varies by assay and sample type. When interpreting serological results from a population-based survey where just a handful of positives are enough to change the programmatic recommendation, small differences in specificity can influence the programmatic decision. Importantly, the higher positivity observed with ELISA in this study does not establish its superior diagnostic accuracy, because no independent reference method for *O. volvulus* infection was available. Serological findings should therefore be interpreted in conjunction with other epidemiological evidence and, where appropriate, entomological surveillance, including O-150 PCR testing of blackflies, in accordance with World Health Organization guidance.

A major finding was the higher positivity observed when the biplex RDT was performed using eluted DBS rather than whole blood. In the paired subset, onchocerciasis positivity increased from 3.8% with whole blood to 7.0% with DBS eluates, while LF positivity increased from 1.2% to 3.3%. Dual positivity for onchocerciasis and LF also increased from 0.2% to 1.0%. These findings indicate that specimen type and processing were associated with substantial differences in observed antibody positivity using the same RDT. Several mechanisms may contribute to this difference, including the effects of blood cellular components on lateral flow, differences in sample matrix and buffer composition, and variation in antibody recovery during DBS elution. However, the present study was not designed to distinguish among these potential mechanisms. The findings are consistent with previous evaluations indicating that specimen type and sample processing can influence antibody detection using Ov16-based RDTs [24, 25].

The greater agreement between the eluted-DBS RDT and the ELISA may reflect differences associated with specimen preparation or assay performance. Overall agreement was 95.65% between the ELISA and eluted-DBS RDT, compared with 94.74% between the ELISA and whole-blood RDT, with corresponding κ values of 0.560 and 0.366, indicating moderate and fair agreement beyond chance, respectively. Negative agreement was high for all pairwise comparisons, whereas positive agreement was substantially lower, indicating greater discordance among participants with positive test results. This pattern is important in hypoendemic settings, where the low prevalence of seropositivity can result in high overall agreement despite differences in the classification of positive results. However, because no independent reference standard was available, these findings cannot determine whether discordance reflects differences in test sensitivity or specificity, nor establish the diagnostic accuracy of either platform.

The three-way comparison further demonstrated the effect of specimen type. Most participants had concordant negative results across the three diagnostic approaches. However, the largest discordant group comprised participants who were positive by the ELISA but negative by both RDT approaches. Importantly, 166 participants were ELISA-positive, whole-blood RDT-negative, but eluted-DBS RDT-positive. This finding indicates that some participants not detected by the whole-blood RDT were detected when the same RDT was performed using an eluate from DBS. Although this does not establish improved diagnostic sensitivity, it demonstrates that specimen processing can alter the classification of participants by the same antibody-based RDT.

Our findings are consistent with previous evaluations reporting differences in Ov16 RDT positivity according to specimen type and testing protocol. Studies have compared direct testing of finger-prick whole blood in the field with laboratory testing of DBS eluates using the same RDT platform, with some evidence that DBS-based testing can yield higher detection [24, 25]. Possible explanations include differences in specimen preparation, antibody recovery during DBS elution, and the volume of specimen and buffer used; however, the contribution of these factors remains uncertain. In addition, the timing of result interpretation can affect recorded positivity, as changes in RDT results have been documented when test strips were read beyond the recommended 30-minute interval.

Age-specific analyses revealed different patterns of antibody positivity across the three diagnostic tests. ELISA positivity was highest among participants aged 10–14 years, whereas whole-blood and eluted-DBS RDT positivity peaked among those aged 15–19 years. Although cumulative exposure would generally be expected to increase with age, the observed pattern did not show a consistent increase in seropositivity among older participants. This finding may reflect differences in historical exposure between age groups, variation in antibody responses or persistence, or differences in the ability of the assays to detect low antibody levels or a change of transmission due to blackfly ecology changes. The relatively high positivity observed among younger participants, particularly children aged 5–14 years, is epidemiologically noteworthy because it may indicate exposure during childhood and warrants consideration in the assessment of recent transmission. However, age-specific seropositivity alone cannot establish when exposure occurred or confirm ongoing transmission, particularly because Ov16 antibodies may persist following exposure. These findings should therefore be interpreted cautiously and alongside complementary epidemiological and entomological evidence [19].

The LF component of the biplex RDT showed the same general pattern as the onchocerciasis component, with higher observed positivity using eluted DBS than whole blood. Although the LF analysis was secondary and restricted to 2, 902 participants with paired specimens, the consistency of the pattern across the onchocerciasis and LF components suggests that specimen type may influence antibody detection in the biplex assay more broadly. However, this study was not designed to establish the diagnostic accuracy of the LF component, and these findings should therefore be interpreted descriptively. From a programme perspective, whole-blood RDTs offer the advantage of rapid testing at the point of care, whereas DBS collection can facilitate specimen storage, transport, and subsequent laboratory testing. The higher observed positivity with eluted DBS therefore needs to be considered alongside the additional requirements for DBS collection, drying, storage, transport, elution, and laboratory processing. The choice of specimen and testing workflow may be particularly relevant in remote areas where maintaining appropriate conditions for whole-blood testing is challenging.

Availing accurate serological diagnostics have remained important considerations for onchocerciasis elimination programme. Recent developments include the evaluation of novel RDTs for *O. volvulus*, including a biplex RDT assessed under field conditions in South Sudan, although further studies are needed to establish its diagnostic performance relative to existing tests [29]. Furthermore, in July 2026, WHO issued an invitation to manufacturers to submit expressions of interest for the evaluation of in vitro diagnostic products for onchocerciasis by its Expert Review Panel for Diagnostics (ERPD). This initiative highlights the ongoing need for reliable diagnostic tools and the importance of improving diagnostic accuracy, accessibility and suitability for implementation under routine programme conditions.

### Limitations

A key limitation was the absence of an independent reference standard for confirming *O. volvulus* infection, which precluded definitive assessment of diagnostic sensitivity and specificity. In addition, the comparison between whole-blood and eluted-DBS RDTs was restricted to the subset of participants tested using both specimen types, limiting the generalisability of these findings. The study was conducted in hypoendemic districts of Ethiopia; therefore, the findings may not be directly generalisable to areas with different transmission intensities or epidemiological characteristics.

## Conclusion and recommendations

In hypoendemic districts of Ethiopia, the SD ELISA identified a higher proportion of antibody-positive participants than the biplex RDT, while the same RDT yielded higher positivity and greater agreement with the ELISA when performed using eluted DBS rather than whole blood. These findings highlight the importance of specimen type when interpreting serological results and selecting surveillance approaches.

For Ethiopia, the eluted-DBS RDT may offer a practical option for decentralized serological screening where laboratory infrastructure is limited, while ELISA may remain useful for testing of larger numbers of specimens in a central laboratory. The choice of platform should also consider the surveillance objective, operational costs, feasibility, and the potential consequences of missed seropositive individuals. Neither approach should be used in isolation to establish whether transmission is ongoing or has been interrupted; entomological assessments are an essential complementary tool for confirming transmission interruption.

Further evaluation under Ethiopian programme conditions is warranted, particularly to assess the operational feasibility and cost of DBS-based RDT testing and confirm its performance across different epidemiological settings. Integration of serological findings with entomological surveillance, including O-150 PCR testing of blackflies, as indicated under World Health Organization guidance, would provide complementary evidence to support decisions about onchocerciasis elimination.

## Data Availability

All data produced in the present study are available upon reasonable request to the authors

## Ethical considerations

Ethical approval for the study was obtained from the Ethics Committee of the Ethiopian Public Health Institute (EPHI). Before enrolment, the study objectives and procedures were explained, and consent and assent were obtained from potential participants or guardians.

## Consent for publication

All authors have read and approved the final manuscript for its submission for publication.

## Data availability

The data supporting the findings of this study are available from the corresponding author upon reasonable request.

## Author Contributions

SS and SMF designed the study, analysed the data, and drafted the manuscript. SS, SMF, KR, BD, AAM, and BM conducted the field and laboratory investigations. SMF, AAM, GT, KB, KR and KG designed and supervised the study. KG, AAM, PL, GT, SMH, and WNG critically reviewed the manuscript.

## Acknowledgments

We thank the participating communities, data collectors, laboratory personnel, and donors for their valuable contributions to this study.

